# pypedigree: Visualising multiple phenotypes and polygenic scores in family cohorts

**DOI:** 10.64898/2026.12.17.26370792

**Authors:** Alexandre Mathieu, Selin Korkmaz, Jean-Madeleine de Saint Agathe, Thomas Bourgeron, Claire S. Leblond, Freddy Cliquet

**Affiliations:** Human Genetics and Cognitive Functions, Institut Pasteur, Université Paris Cité, CNRS UMR 3571, Paris, France; Department of Medical Genetics, AP-HP, Sorbonne Université, Hôpital de la Pitié-Salpêtrière, Paris, France

## Abstract

**Summary:** Family studies collect multiple diagnoses, clinical scores and genetic results for each individual. Comparing families requires a unified visualisation that presents the data together with their relationships. pypedigree is a Python library and command-line tool that turns input files into pedigrees with consistent legends and scales across families. It shows multiple phenotypes per symbol and polygenic scores or other quantitative traits on a curve beside each symbol. pypedigree follows the 2022 NSGC nomenclature, draws large and consanguineous pedigrees and produces interactive SVG that can be embedded in web applications. To safeguard sensitive clinical data, we also provide a browser-based version that does not upload any data.

**Availability and implementation:** pypedigree is available on PyPI and on GitHub at https://github.com/bourgeron-lab/pypedigree under the MIT licence. The described version (1.0.0) is archived at https://doi.org/10.5281/zenodo.25257845. A web version running in the browser is available at https://bourgeron-lab.github.io/pypedigree/.

**Supplementary information:** Supplementary data are available with this preprint.

## 1. Introduction

Pedigrees are fundamental to human genetics. They are used by clinicians to reach diagnosis, but also to decide whom to test in families. Geneticists use them to check variant segregation according to a condition; cohort studies use them to describe recruited families. Most family-based studies include them in their figures. Pedigree symbols follow the nomenclature of the National Society of Genetic Counselors (Bennett et al., 2008). In 2022 it was updated to include, for instance, distinction between sex and gender, or assisted reproduction (Bennett et al., 2022). Drawing accurate pedigrees is tedious. Existing tools fall into two categories. Interactive editors such as pedigreejs (Carver et al., 2018), QuickPed (Vigeland, 2022), DrawPed (Schönberger et al., 2024) and commercial tools draw one family at a time, manually. They do not scale to cohorts of hundreds of families, and every change in the data means redrawing the figure. R packages such as kinship2 (Sinnwell et al., 2014), Pedixplorer (Le Nézet et al., 2025) or ggpedigree (Garrison, 2026) draw from files, but do not follow the 2022 nomenclature, and cannot place polygenic scores. Nowadays, Python is at the core of many pipelines and web services, yet it has no maintained library doing this.

Our open-source tool pypedigree fills this gap. It reads PLINK files used in genetics, extended with named columns for phenotypes, free-text annotations and standard notation. It draws publication-ready PNG, PDF or SVG files and also offers interactive SVG that can be embedded in web applications. It runs from the command line, Python or a web page.

## 2. Features and implementation

**Input**. pypedigree reads the six-column pedigree format (family, individual, father, mother, sex and phenotype). In addition to PLINK .fam and .ped files (Chang et al., 2015), it reads CanRisk files (v1 to v4, cancers, gene tests, PRS) (Carver et al., 2021) and GA4GH Phenopackets JSON (Jacobsen et al., 2022) (with HPO terms (Gargano et al., 2024) as binary columns). When a file has a header, columns are matched by name rather than position, and common aliases are accepted. Named columns add: date of birth (ordering siblings, optionally strictly), twins, deceased and proband status, the 2022 pedigree nomenclature codes, notes written under the identifier and any number of phenotypes. A column’s prefix defines how it is drawn: b_ binary, g_ gradient, c_ categorical, o_ outline, cr_ carrier status, PGS_ polygenic score, z_ normally distributed trait. A column without prefix gets an inferred type from its values. Phenotypes can also be joined from a .pheno table or from a pandas DataFrame. Pedigrees can also be built from code using the PedigreeBuilder API. Problems such as unknown codes have their dedicated warning and error classes.

### Notation

The symbols follow the 2022 NSGC nomenclature (Bennett et al., 2022), including its new elements: sex and gender identity drawn separately and carrier results as sectioned symbols, one section per gene or condition (with the older notation still available, half-filled symbol or central dot). The rest of the standard notations are shown in Fig. 1a and Supplementary Fig. S1.

**Figure 1.**
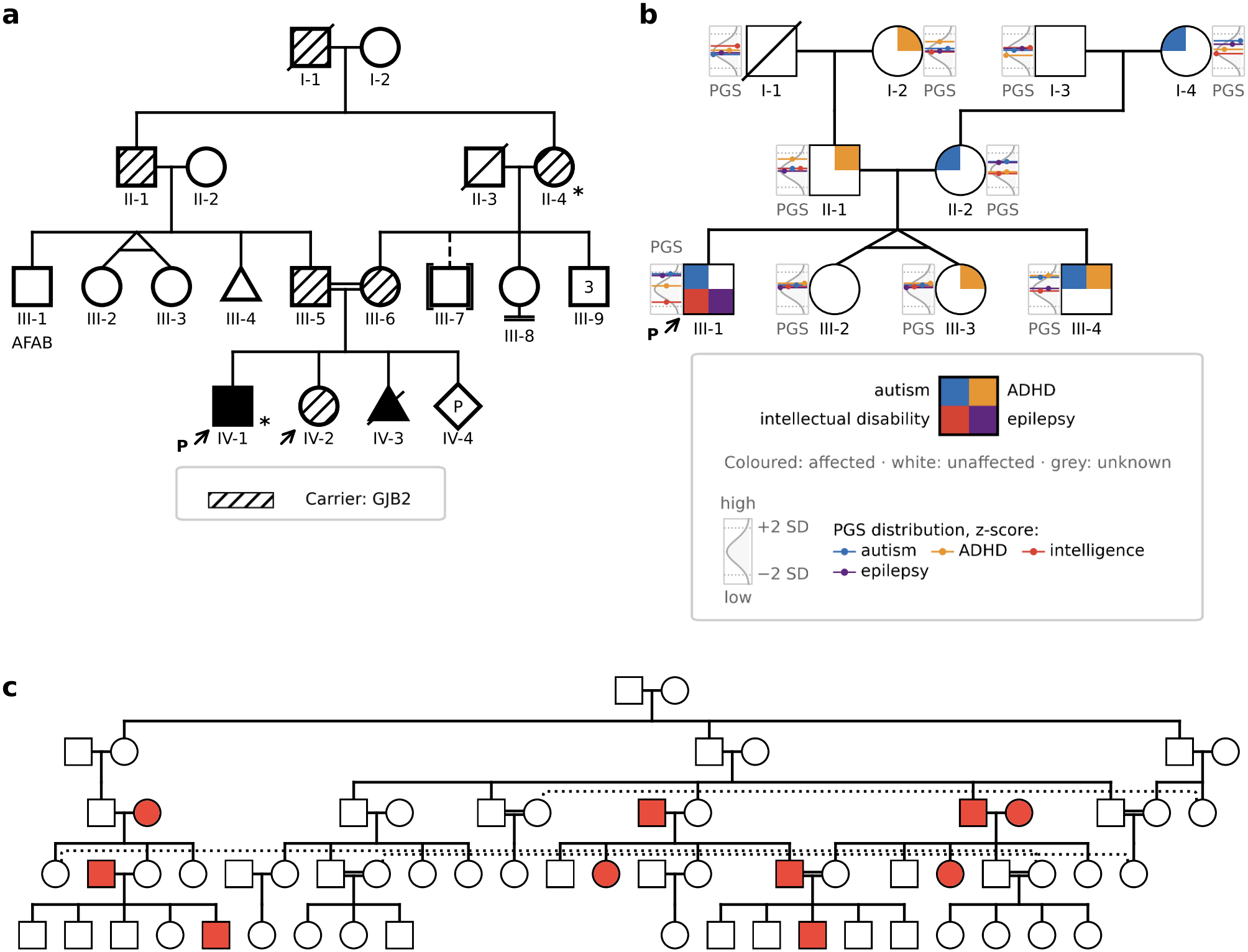
Pedigrees drawn by pypedigree from standard pedigree files. **(a)** The 2022 NSGC nomenclature in a four-generation family (full symbol set in Supplementary Fig. S1). It illustrates carriers of a recessive GJB2 variant (patterned), first cousins III-5 and III-6 automatically detected as consanguineous (double line), a man assigned female at birth (III-1, AFAB), documented evaluations (II-4, IV-1), the affected proband (IV-1), the consultand (IV-2), and grouped individuals (III-9). **(b)** Four phenotypes per individual displayed in quadrants along with four polygenic scores on a single curve beside each symbol. Each score is a marker that uses its trait colour on a z-score scale, with ±2 SD marked. **(c)** A generated pedigree of 60 individuals over five generations with five consanguineous unions and one binary trait (red). Three individuals are drawn twice to keep sibship lines from overlapping; they are joined by dotted lines. Labels are hidden at this size. Each panel represents a synthetic family drawn by pypedigree 1.0.0. Drawing options are provided in the Supplementary Note.

### Phenotypes and polygenic scores

Each symbol is divided in up to four quadrants, one per phenotype. With more than four phenotypes (or as an option) they become horizontal bands. Colours are automatically selected to stand apart from the colours already in use (Fig. 1b). A quantitative trait is drawn as a gradient (from white to its trait colour), or in clinical steps with named thresholds (the value is also written inside the symbol when it fits; Supplementary Fig. S2).

Polygenic scores and any normally distributed trait given with its population mean and SD (*e*.*g*. IQ, mean 100 and SD 15), are drawn as a small normal curve beside the symbol, one per kind of trait, with one marker per score in its trait’s colour (Fig. 1b). The position of the marker comes from the score as either a z-score (default), a percentile or a min-max scale within the entire pedigree (dotted lines mark the ±2 SD). Z-scores assume a matching reference population, and pedigree min-max values are not population percentiles.

### Layout

pypedigree operates in four stages (parser, data model, layout and renderer), each of which can be used and tested on its own. The layout stage only computes coordinates. Individuals are placed generation by generation. Descendants of each couple are packed as a block against the outline of their neighbours, so the children of two couples and sibship lines never overlap. As per pedigree nomenclature, every line is horizontal or vertical.

Consanguinity loops are the most complex part. Siblings are ordered so that the two branches of a loop meet, unless birth order must be kept strictly (an option). If it is not possible to draw a loop without a sibship line running over another, then a partner is drawn a second time and both copies are joined by a dotted line running above their row. Fig. 1c shows a generated pedigree of 60 individuals with five of those unions; only three individuals are drawn twice. Alternatively, loops can be drawn without any copy: lines then cross, one hopping over the other (Supplementary Fig. S3).

Spacing grows to accommodate labels, notes and score curves. An experimental circular layout is also proposed (Supplementary Fig. S4).

### Output and embedding

pypedigree can produce PNG, PDF or SVG files with matplotlib (Hunter, 2007). It can also produce an interactive SVG without matplotlib, with scoped ids and CSS (Supplementary Fig. S5). The interactive SVG can be embedded in a web page, and the host page can add interactivity such as popups, links to other pages or even draw an overlay without parsing the drawing. Parsing, layout and the SVG renderer can also run in a browser through Pyodide (Chatham et al., 2026). In a Jupyter notebook, a pedigree built with the API is displayed inline. A simple example is provided as supplementary material to show how to use pypedigree in a Python environment.

### Engineering

pypedigree supports Python 3.10 to 3.14. We designed an automated suite of 2,607 unit, integration and visual regression tests. Continuous integration runs the tests on Linux, macOS and Windows. In addition, geneticists manually checked drawings of 150 multiplex pedigrees against their input files (a visual check, not a measured error rate). The documentation includes a user guide in HTML and PDF, an API reference and a gallery of examples.

## 3. Performance and use

### Scaling

We timed parsing, the layout and the rendering of synthetic pedigrees of increasing size, with 10 to 20,000 individuals. Each was a family starting from a founder couple, with loops, second partners, twins, two phenotypes and a polygenic score (Supplementary Fig. S6). When not using matplotlib, a 10-individual pedigree is drawn in 1.1 ms, a 100-individual family in 8.6 ms, and 20,000-individual pedigrees in 6.3 s, keeping even massive pedigrees practical. Our design choices keep memory usage low: a 20,000-individual pedigree uses 611 MB of peak memory without matplotlib. The PNG output is slower than SVG because it renders through matplotlib rather than generating the figure directly.

### Batch rendering

A single command draws a whole cohort, one file per family. The parser normalises values over the whole file, thus each family is drawn using the same colours, scales and legend as in a figure of the entire cohort. This makes it easy to compare families. Additionally, drawing 1,000 trios and quartets takes 1.62 s as SVG, and 69 s as PNG.

### Use in our laboratory

pypedigree draws the pedigrees in several of our laboratory’s in-house tools. In our cohort genetics application, it draws each family with its quality-control results highlighted on the pedigree, and also shows how variants segregate within the family. The same drawings go into the genetic reports sent to each family’s referring geneticist. In our clinical database, it shows each individual’s diagnoses alongside continuous clinical scores (*e*.*g*. IQ, ADHD-RS), as quadrants and gradient bands (see Supplementary Fig. S2). These uses rely on the SVG output: its scoped ids and CSS let several drawings sit on one page, and per-individual classes let the host tool highlight individuals without changing the drawing.

### A web application with no installation

A static web page can run pypedigree in the browser through Pyodide (Chatham et al., 2026), with no installation and no upload of data, which is important for clinical data. The user drops in or pastes pedigree data, picks options, and the output is a PNG or an interactive SVG that can be downloaded or embedded in another page. Eleven synthetic examples are provided, along with a help page with a tutorial, a description of the file format and a guide to reading the figures (Supplementary Fig. S5 shows the same SVG in a host page).

## 4. Comparison with existing tools

Supplementary Table S1 compares pypedigree with ten pedigree drawing tools on 21 features. Several tools draw the classic notation well, including twins, consanguineous unions, loops and multiple partners. kinship2 (Sinnwell et al., 2014), Pedixplorer (Le Nézet et al., 2025), pedigreejs (Carver et al., 2018) and Madeline 2.0 (Trager et al., 2007) can also split a symbol to show several phenotypes. pypedigree differs in four ways.

First, among the tools examined, we found no other that draws the 2022 symbols for gender identity and sectioned carrier results (Bennett et al., 2022). Second, no other tool places polygenic scores and other normally distributed traits on a distribution next to each individual; Pedixplorer and ggpedigree (Garrison, 2026) can only colour a symbol by a numeric trait. Third, none of the existing tools is a Python library: ped_draw (Velinder et al., 2020) is a Python script with no programming interface, and the others are written in R, JavaScript, Perl or C++. Fourth, unlike server-based tools, its web version runs entirely in the browser, as pedigreejs and HaploForge (Tekman et al., 2017) also do, whereas the Shiny applications (Pedixplorer, QuickPed (Vigeland, 2022)), DrawPed (Schönberger et al., 2024), ped_draw and Madeline send the pedigree to a server.

While the editors remain the better choice for drawing a single family by hand, pypedigree is aimed at drawing from files, from scripts and inside other applications.

## 5. Conclusion

pypedigree turns standard pedigree files into figures that follow the current nomenclature, from one family to a whole cohort. It shows several phenotypes, clinical scores, polygenic scores and other quantitative traits on each individual. It is used from the command line, from Python, or from a web page, and its SVG can be embedded in other applications. This makes the pedigree a figure that pipelines can regenerate whenever the data change, rather than one drawn again by hand. Several of our laboratory’s tools depend on it day to day, so pypedigree will continue to be developed and maintained. Issues and contributions are welcome on GitHub.

## Data Availability

The figure and benchmark scripts, inputs and example notebook are available in the paper/ directory on GitHub (https://github.com/bourgeron-lab/pypedigree) and archived in the pypedigree 1.0.1 Zenodo release (https://doi.org/10.5281/zenodo.25296709)

## Data availability

All pedigrees shown are synthetic. The figure and benchmark scripts, inputs and example notebook are available in the paper/ directory on GitHub (https://github.com/bourgeron-lab/pypedigree) and archived in the pypedigree 1.0.1 Zenodo release (Mathieu and Cliquet, 2026).

## Author contributions (CRediT)

Alexandre Mathieu (Conceptualization [equal], Methodology [equal], Software [lead], Validation [equal], Writing - Original Draft [supporting]), Selin Korkmaz (Methodology [supporting], Validation [equal], Writing - Review & Editing [supporting]), Jean-Madeleine de Saint Agathe (Writing - Review & Editing [supporting]), Thomas Bourgeron (Writing - Review & Editing [supporting], Supervision [supporting], Funding acquisition [equal]), Claire S. Leblond (Conceptualization [equal], Methodology [supporting], Writing - Review & Editing [supporting], Funding acquisition [equal]) and Freddy Cliquet (Conceptualization [equal], Methodology [equal], Software [supporting], Validation [equal], Writing - Original Draft [lead], Supervision [lead]).

## Acknowledgements

**Use of AI**. Earlier versions of pypedigree were written without AI from 2017 onwards. Versions 0.4–1.0.0 were implemented using Claude Code (Anthropic; Claude Opus 4.8 in April– May 2026 and Claude Opus 5.5 in October–December 2026) from an author-written specification covering the choice and interpretation of nomenclature, symbol designs, and diagram layout. Claude Opus 5.5 was also used to write the benchmark scripts. The authors reviewed all generated code and verified it with an automated test suite and manual testing, including on 150 multiplex pedigrees. AI (Claude Opus 5.5) was used only for editorial feedback on the manuscript, not to generate its content. The authors take full responsibility for the software and this article.

## References

R. L. Bennett, K. S. French, R. G. Resta et al. Standardized human pedigree nomenclature: Update and assessment of the recommendations of the National Society of Genetic Counselors. Journal of Genetic Counseling, 17(5):424–433, 2008. doi: 10.1007/s10897-008-9169-9.

R. L. Bennett, K. S. French, R. G. Resta et al. Practice resource-focused revision: Standardized pedigree nomenclature update centered on sex and gender inclusivity: A practice resource of the National Society of Genetic Counselors. Journal of Genetic Counseling, 31(6):1238–1248, 2022. doi: 10.1002/jgc4.1621.

T. Carver, A. P. Cunningham, C. Babb de Villiers et al. pedigreejs: A web-based graphical pedigree editor. Bioinformatics, 34(6):1069–1071, 2018. doi: 10.1093/bioinformatics/btx705.

T. Carver, S. Hartley, A. Lee et al. CanRisk Tool-A Web Interface for the Prediction of Breast and Ovarian Cancer Risk and the Likelihood of Carrying Genetic Pathogenic Variants. Cancer Epidemiology, Biomarkers & Prevention, 30(3):469–473, 2021. doi: 10.1158/1055-9965.EPI-20-1319.

C. C. Chang, C. C. Chow, L. C. Tellier et al. Second-generation PLINK: Rising to the challenge of larger and richer datasets. GigaScience, 4(1):7, 2015. doi: 10.1186/s13742-015-0047-8.

H. Chatham, G. Choi, M. Droettboom et al. Pyodide 314.0.8. Zenodo, 2026. doi: 10.5281/zenodo.24207982.

M. A. Gargano, N. Matentzoglu, B. Coleman et al. The Human Phenotype Ontology in 2024: Phenotypes around the world. Nucleic Acids Research, 52(D1):D1333–D1346, 2024. doi: 10.1093/nar/gkad1005.

S. M. Garrison. ggpedigree: Visualizing pedigrees with ‘ggplot2’ and ‘plotly’. Journal of Open Source Software, 11(118):9434, 2026. doi: 10.21105/joss.09434.

J. D. Hunter. Matplotlib: A 2D graphics environment. Computing in Science & Engineering, 9(3):90–95, 2007. doi: 10.1109/MCSE.2007.55.

J. O. B. Jacobsen, M. Baudis, G. S. Baynam et al. The GA4GH Phenopacket schema defines a computable representation of clinical data. Nature Biotechnology, 40(6):817–820, 2022. doi: 10.1038/s41587-022-01357-4.

L. Le Nézet, J. Sinnwell, A. Letko et al. Pedixplorer: A Bioconductor package to streamline pedigree design and visualization. Bioinformatics, 41(6):btaf329, 2025. doi: 10.1093/bioinformatics/btaf329.

A. Mathieu and F. Cliquet. Pypedigree 1.0.1. Zenodo, 2026. doi: 10.5281/zenodo.25296709.

J. Schönberger, R. Steinhaus, and D. Seelow. Drawing human pedigree charts with DrawPed. Nucleic Acids Research, 52 (W1):W61–W64, 2024. doi: 10.1093/nar/gkae336.

J. P. Sinnwell, T. M. Therneau, and D. J. Schaid. The kinship2 R package for pedigree data. Human Heredity, 78(2):91–93, 2014. doi: 10.1159/000363105.

M. Tekman, A. Medlar, M. Mozere et al. HaploForge: A comprehensive pedigree drawing and haplotype visualization web application. Bioinformatics, 33(24):3871–3877, 2017. doi: 10.1093/bioinformatics/btx510.

E. H. Trager, R. Khanna, A. Marrs et al. Madeline 2.0 PDE: A new program for local and web-based pedigree drawing. Bioinformatics, 23(14):1854–1856, 2007. doi: 10.1093/bioinformatics/btm242.

M. Velinder, D. Lee, and G. Marth. ped_draw: Pedigree drawing with ease. BMC Bioinformatics, 21(1):569, 2020. doi: 10.1186/s12859-020-03917-4.

M. D. Vigeland. QuickPed: An online tool for drawing pedigrees and analysing relatedness. BMC Bioinformatics, 23(1):220, 2022. doi: 10.1186/s12859-022-04759-y.

