## supplementary for "pypedigree: Visualising multiple phenotypes and polygenic scores in family cohorts"


#### Supplementary Note

##### Figure rendering and drawing parameters

All pedigree figures were generated from synthetic data using pypedigree 1.0.0 with default `PedigreeStyle` options except `dpi=300` and `min_font_size=6` (ensuring a 6 pt minimum text size). Composite figures (Fig. 1 and Supplementary Figs. S1–S4) were assembled with matplotlib by rendering pedigrees as vectors into figure axes and placing standalone 600 dpi pypedigree legends beneath panels where shown.

- **Fig. 1:** Panel **a** uses `font_size=6` and `text_scale=3.0`; panel **b** uses `font_size=6`, `text_scale=1.5`, quadrant layout (`phenotype_layout="auto"`), and four PGS on a z-score scale (`pgs_scale="zscore"`) coloured by trait (`#386eb2` autism, `#e59635` ADHD, `#5e287e` epilepsy, `#d34436` intelligence). Panels **a** and **b** use the `minimal` legend style (`font_size=6`, custom key note). Panel **c** shows a 60-individual generated family (seed 7, consanguinity probability 0.25, one binary trait) with `font_size=4`, `show_labels=False`, and no legend.
- **Supplementary Fig. S1:** One `PedigreeBuilder` pedigree per cell at uniform scale (0.6 cm per layout unit, `font_size=6`, no legend), with individual IDs hidden post-render so symbol annotations remain visible.
- **Supplementary Fig. S2:** All panels use `font_size=6` and the Fig. 1 minimal legend style. Panel **a** uses `phenotype_layout="bands"` with numeric `band_text="value"`, clinical step thresholds for `SRS` (`60`, `66`, `76`; `mild`, `moderate`, `severe`) and inverted `IQ` (`70`, `85`; `ID`, `borderline`), and a gradient scale (`0-54`) for `ADHD-RS`. Panels **b** and **c** use `pgs_scale="zscore"`, trait-matched colours, and `show_pgs_values=True` (with pTDT deviations in **c** calculated as $(\text{child} - \text{mid-parent})/\sqrt{1/2}$ (Weiner *et al.* 2017)).
- **Supplementary Fig. S3:** All four combinations of `sibling_order` and `loops` drawn at a single scale (`font_size=6`, `text_scale=3.72`, `generation_gap=2.8`, no legend).
- **Supplementary Fig. S4:** Fig. 1c pedigree rendered with `circular=True`, `font_size=6`, `show_labels=False`, and the Fig. 1 minimal legend.
- **Supplementary Fig. S5:** Fig. 1b family rendered via `render_interactive_svg` (`font_size=13`, `pgs_scale="zscore"`, `show_legend=False`, `id_prefix="syn1-"`, `responsive=True`) inside a host HTML page styling `.node.variant .shape`, screenshotted in Chrome while selecting `III-1` and hovering `III-4`.
- **Supplementary Fig. S6:** Benchmarks run on pypedigree 1.0.0, Python 3.14.2, and matplotlib 3.11.2 (Apple M4 Max, 16 cores, 64 GB RAM, macOS 27.2.1; seed `20261118`, median of 5 runs per size in fresh processes) on synthetic families with 1–5 children per couple, 80% partnered, 3% consanguinity, 3% second partners, 3% twins, two binary traits, and one PGS.

##### Benchmark methods

Synthetic pedigrees of 10 to 5,000 individuals (10 to 20,000 for SVG-only runs) were generated from a fixed seed (`20261118`; `20261118 + n` per size) by growing one family generation by generation from a single founder couple (1–5 children per couple, 80% partnered with married-in spouses added only upon a couple's first child, 3% consanguineous unions between different sibships in the same generation, 3% second partners, and 3% twin sibships; two binary traits as quadrants and one PGS). Each size ran in a fresh Python process to isolate peak memory (max RSS); `--svg-only` runs omitted PNG rendering so `matplotlib` was never imported. After a warm-up on a 10-individual pedigree, each stage (`parse_pedigree`, `compute_layout`, PNG `render_pedigree`, and SVG `render_interactive_svg`) was timed five times and the median reported. Both rendering timings include layout computation; SVG timing measures string generation only and excludes browser opening or rendering. Batch performance was measured on one file of 1,000 synthetic trios and quartets using `render_families` and a per-family loop (`pypedigree` 1.0.0, Python 3.14.2, `matplotlib` 3.11.2, Apple M4 Max, 64 GB RAM, macOS 27.2.1).

#### Supplementary figures

#### Supplementary tables

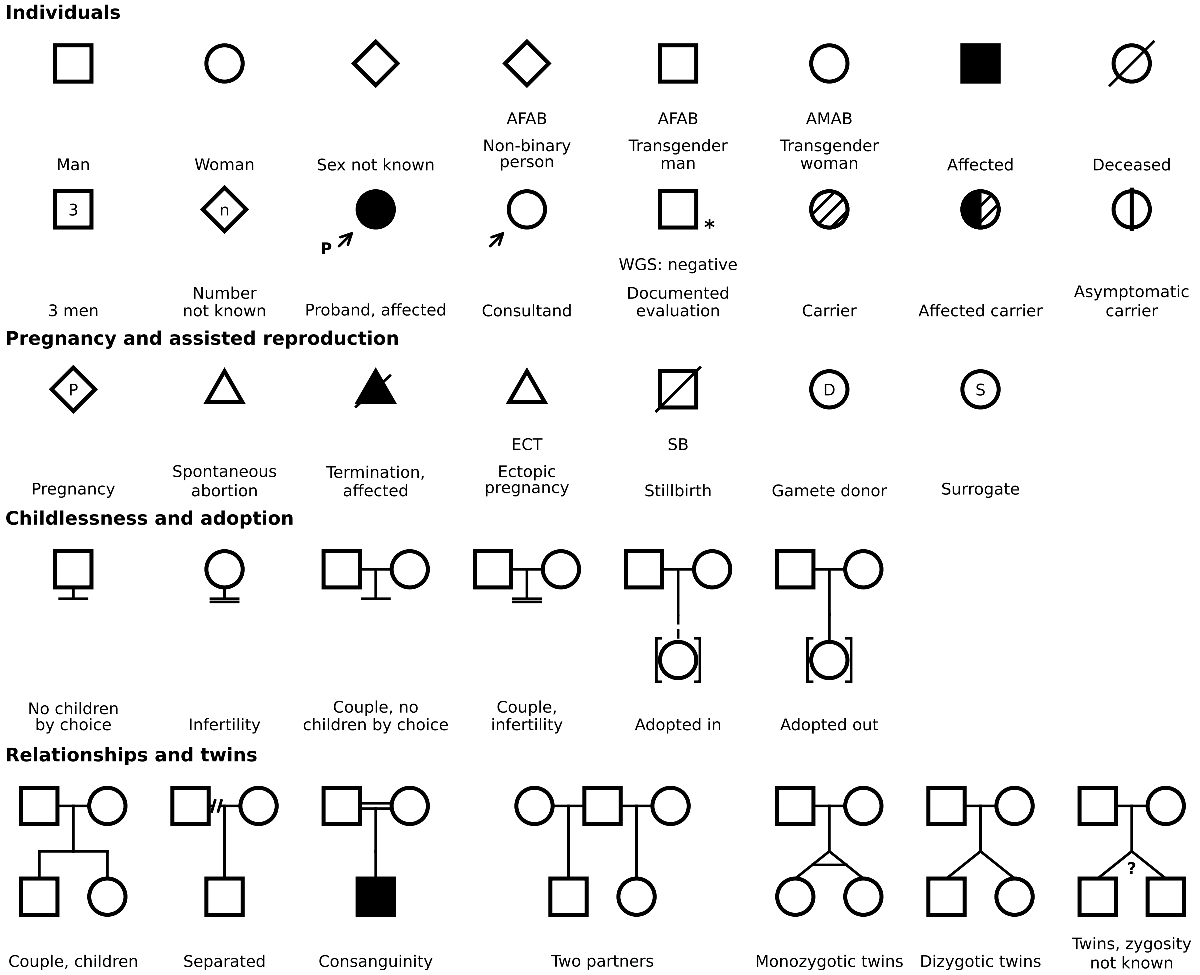


Supplementary Figure S1. **The 2022 NSGC notation drawn by pypedigree.** *The 2022 NSGC pedigree symbols (Bennett* et al. *2022) implemented in pypedigree 1.0.0.* ***Individuals:*** *male, female and unknown sex; non-binary and transgender individuals annotated with sex assigned at birth (AFAB, AMAB); affected and deceased status; multiple individuals (`3`, `n`); affected proband (`P` and arrow) and consultand (arrow); documented evaluation (`*` with result); and carrier states (patterned carrier, affected carrier and asymptomatic vertical-line carrier).* ***Pregnancy and assisted reproduction:*** *ongoing pregnancy (`P`), spontaneous abortion, affected termination, ectopic pregnancy (`ECT`), stillbirth (`SB`), gamete donor (`D`) and surrogate (`S`).* ***Childlessness and adoption:*** *childlessness by choice and infertility for individuals or couples, adoption in (brackets with dashed descent line) and adoption out (brackets with solid descent line).* ***Relationships and twins:*** *couple with children, separated couple (double slash), consanguineous union (double line), multiple partners, and monozygotic, dizygotic and unknown-zygosity (`?`) twins. Each cell is a synthetic mini-pedigree built with `PedigreeBuilder` at a uniform scale with individual IDs hidden.*

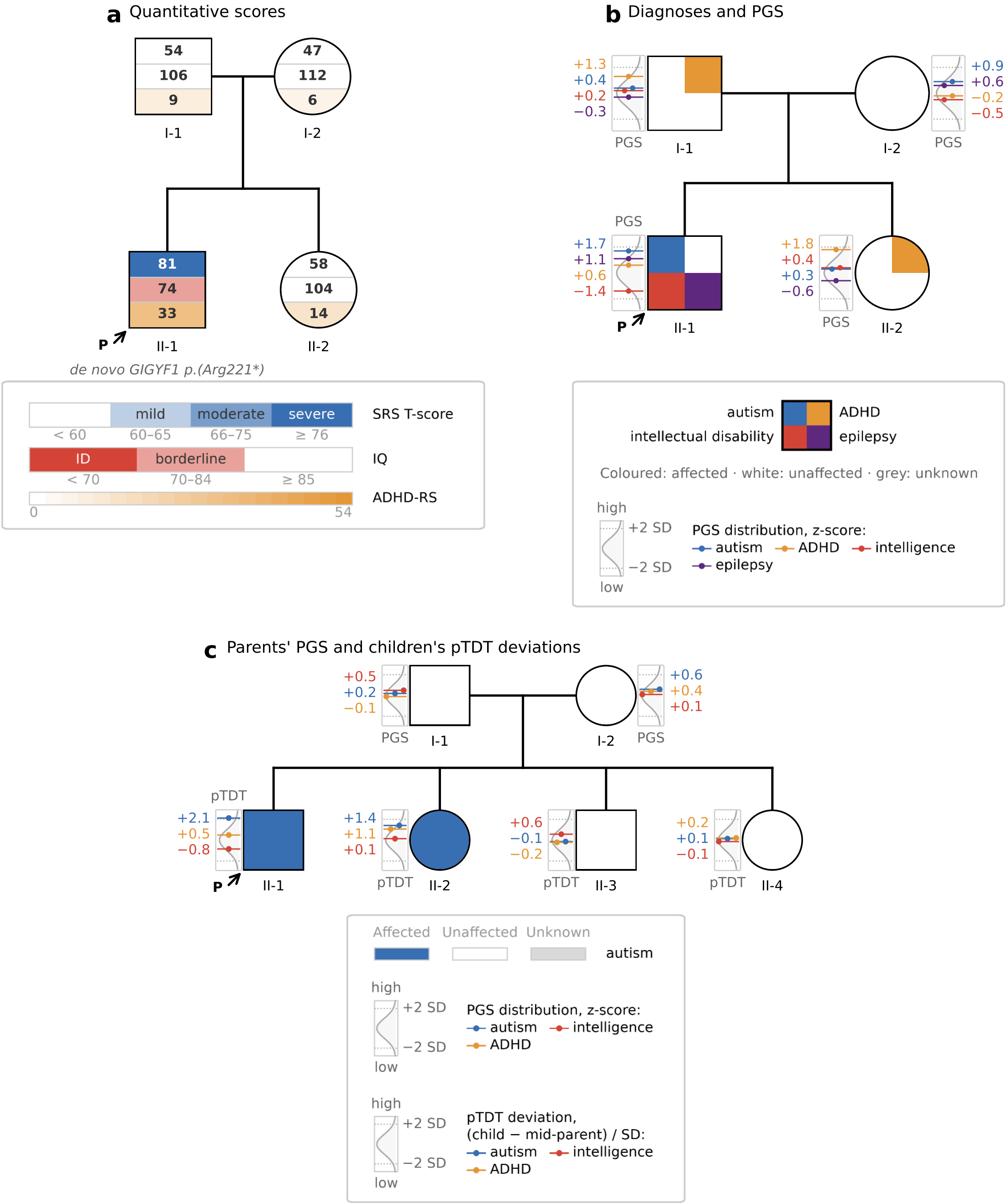



Supplementary Figure S2. **Various types of traits in multiple pedigrees.** ***(a)*** *A quartet with three quantitative scores as bands, SRS T-score and IQ using clinical steps, and ADHD-RS as a gradient; the proband's de novo variant is written below his identifier.* ***(b)*** *A quartet with four diagnoses in quadrants and four PGS.* ***(c)*** *Two parents with their PGS and four children with their pTDT deviations (Weiner* et al. *2017) for three PGS.*

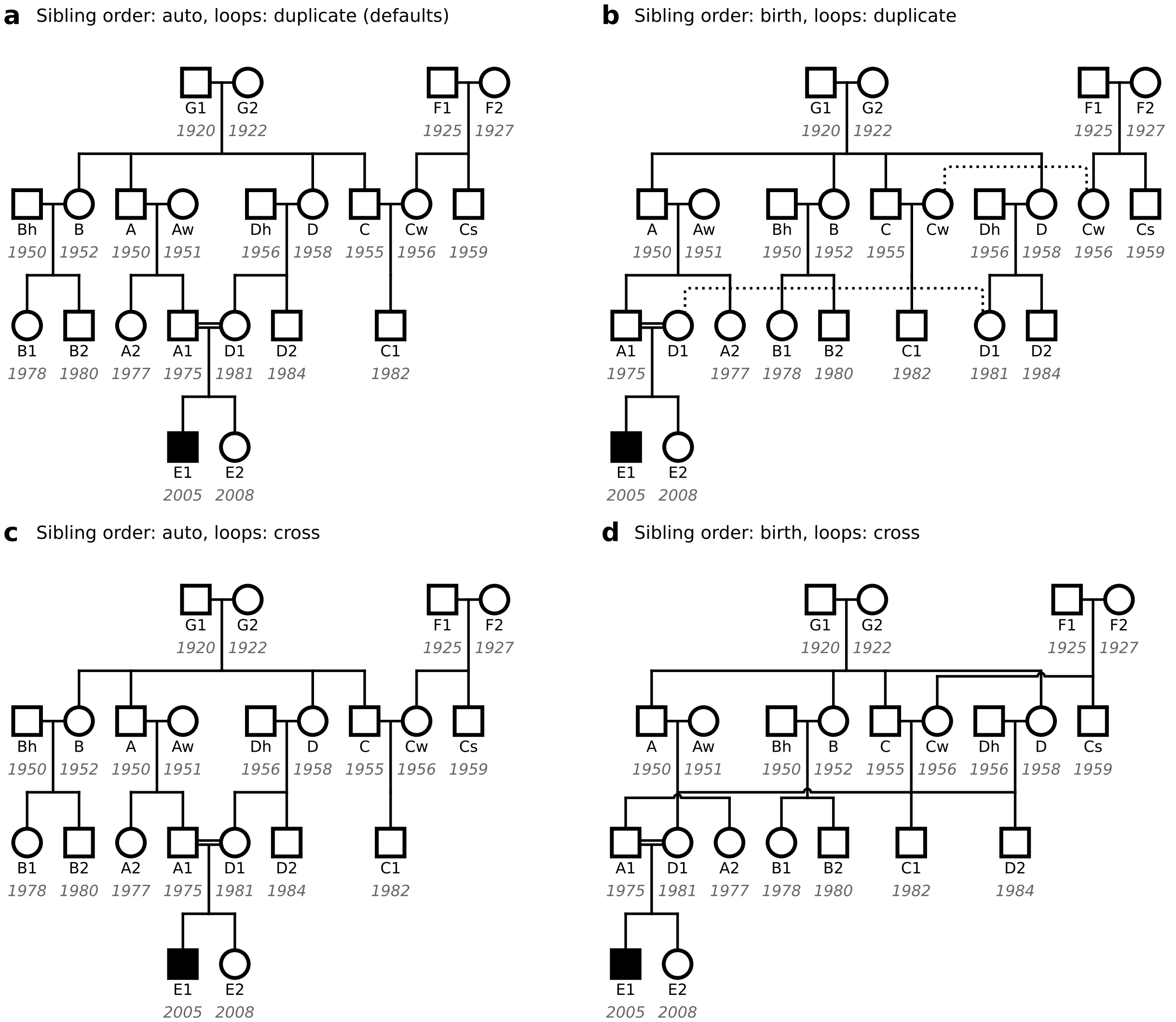


Supplementary Figure S3. **Sibling order and loops.** *Two parameters allow the user to control the order of siblings and the handling of loops in the pedigree.* ***a.*** *Sibling “order: auto” and “loops: duplicate” (defaults) allow the layout to show multiple instances of the same individual and to reorder siblings if it avoids crossing lines or creating duplicated instances.* ***b.*** *Sibling “order: birth” and “loops: duplicate” constrain the layout to show siblings in birth order and still allow duplicate instances of a single individual to avoid crossing lines.* ***c.*** *Sibling “order: auto” and “loops: cross” allow the layout to reorder siblings if it avoids crossing lines and do not allow duplicated instances, instead allowing for line crossings.* ***d.*** *Sibling “order: birth” and “loops: cross” constrain the layout to show siblings in birth order and allow line crossings.*

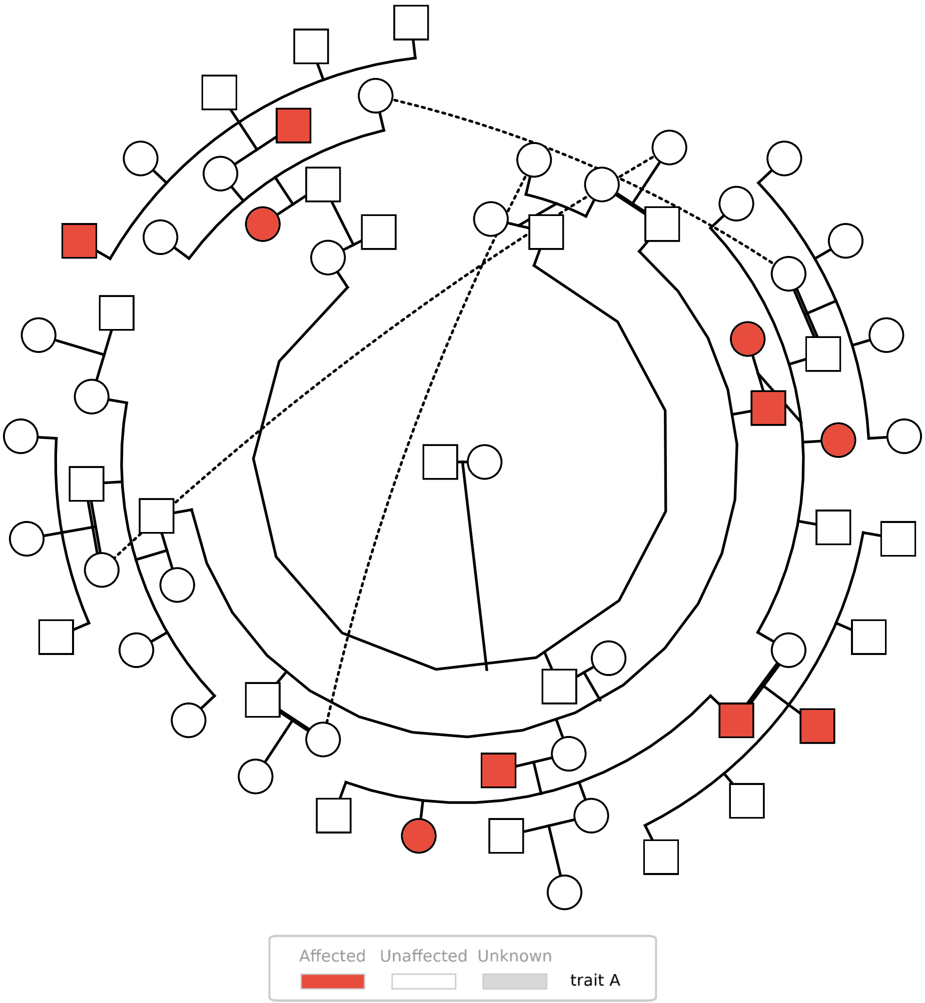


Supplementary Figure S4. **Circular layout.** *The 60-person pedigree of Fig. 1c in the circular layout: founders at the centre, one ring per generation.*

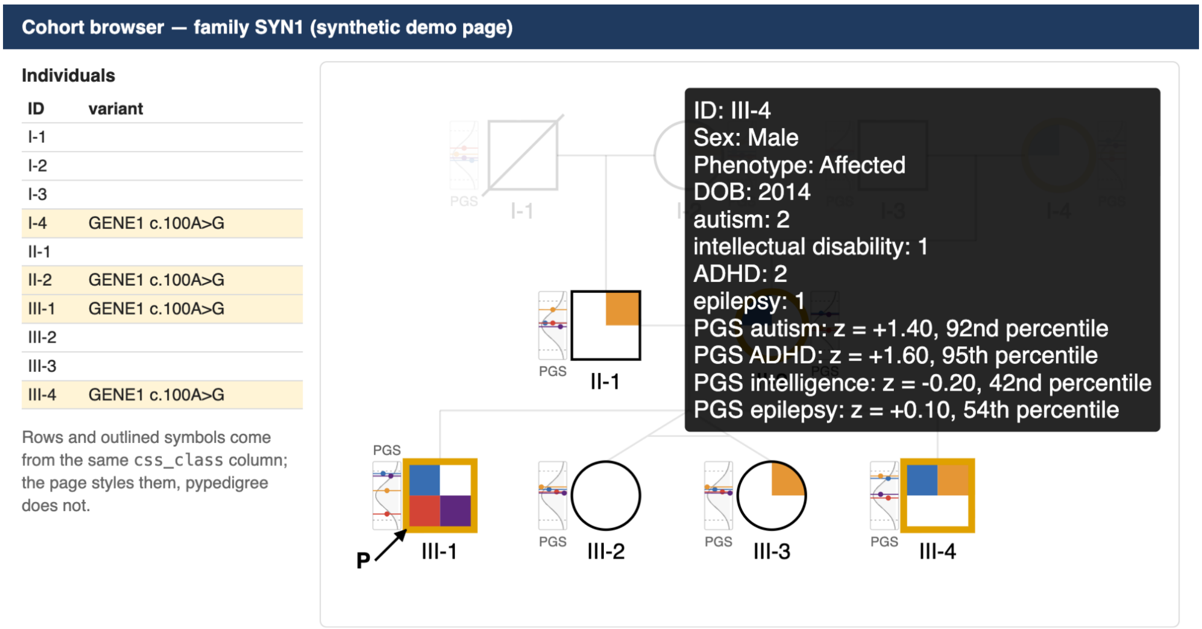



Supplementary Figure S5. **Embedded SVG.** *The interactive SVG of the Fig. 1b family inlined in a host page.*

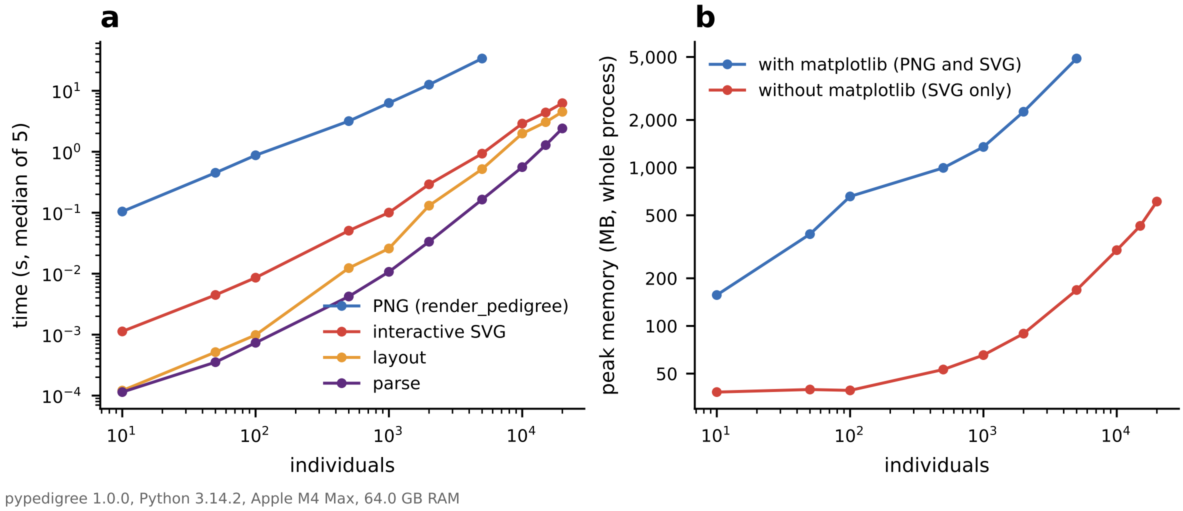



Supplementary Figure S6. **Benchmark of pypedigree.** ***(a)*** *The scaling of the different stages of pypedigree in terms of time while drawing pedigrees of increasing sizes (10 to 20,000 individuals except for PNG that stops at 5,000).* ***(b)*** *The memory usage of pypedigree while drawing pedigrees of increasing sizes (10 to 20,000 individuals except for matplotlib's run that stops at 5,000).*

Supplementary Table S1. **Comparison with existing pedigree drawing tools.** *Comparison on 21 key characteristics.*

| feature | pyped | k2 | Pdx | gg | pt/QP | pjs | DP | pd | HF | Mad | HP |
|---|---|---|---|---|---|---|---|---|---|---|---|
| form | lib, CLI, web | lib | lib, web | lib | lib, web editor | lib, web editor | web editor | CLI, web | web editor | CLI, web | GUI editor, CLI |
| language | Python | R | R | R | R | JS | Perl/JS | Python | JS | C++ | Perl |
| reads PLINK | ✓ | ◐ | ✓ | ◐ | ◐ | ◐ | ✓ | ◐ | ◐ | ◐ | ✓ |
| reads CanRisk / Phenopackets | ✓ | ✗ | ✗ | ✗ | ✗ | ◐ (CanRisk) | ✗ | ✗ | ✗ | ✗ | ✗ |
| batch rendering | ✓ | ◐ | ◐ | ✓ | ◐ | ✗ | ◐ | ◐ | ◐ | ✓ | ◐ |
| scripting API | ✓ | ✓ | ✓ | ✓ | ✓ | ✓ (JS) | ◐ | ✗ | ✗ | ✗ | ✗ |
| NSGC 2022 | ✓ | ✗ | ✗ | ✗ | ✗ | ✗ | ✗ | ✗ | ✗ | ✗ | ✗ |
| carrier notation | ✓ | ✗ | ◐ | ◐ | ◐ | ◐ | ✗ | ✗ | ✗ | ◐ | ✗ |
| multi-phenotypes | ✓ | ✓ ($\leq 4$) | ✓ | ◐ | ◐ | ✓ | ✗ | ✗ | ✗ | ✓ | ✗ |
| quantitative trait | ✓ (gradient, clinical steps) | ✗ | ◐ (colour) | ◐ (colour) | ✗ | ✗ | ✗ | ✗ | ✗ | ✗ | ✗ |
| PGS curve | ✓ | ✗ | ✗ | ✗ | ✗ | ✗ | ✗ | ✗ | ✗ | ✗ | ✗ |
| twins | ✓ | ✓ | ✓ | ◐ | ✓ | ✓ | ✗ | ✗ | ✗ | ✓ | ◐ |
| consanguinity | ✓ | ✓ | ✓ | ? | ✓ | ✓ | ✓ | ✗ | ✓ | ✓ | ✓ |
| loops, multi-partners | ✓ | ✓ | ✓ | ✓ | ✓ | ✓ | ◐ | ✗ | ◐ | ✓ | ✓ |
| other NSGC symbols | ✓ | ◐ | ✓ | ◐ | ◐ | ✓ | ◐ | ✗ | ✗ | ✓ | ◐ |
| largest documented (individuals) | 20,000 (Fig. S6) | 41 | 500 (app limit) | ? | ~100 | ? | ? | 26 | 13,000 | 52 | 38 |
| interactive output | ✓ | ✗ | ✓ | ✓ | ◐ | ✓ | ◐ | ✗ | ✓ | ◐ | ✗ |
| output built for embedding | ✓ | ✗ | ◐ | ✓ | ✗ | ✓ | ◐ | ◐ | ✗ | ✓ | ✗ |
| web version | client-side | ✗ | server | ✗ | server | client-side | server | server | client-side | server | ✗ |
| licence | MIT | GPL $\geq 2$ | Artistic-2.0 / GPL-3 | GPL $\geq 3$ | GPL-3 | GPL-3+ | CC BY-SA 4.0 | MIT | GPL-3 | GPL-2 | GPL-2 |
| last release/commit | 2026-11 | 2025-09 (low) | 2026-11 | 2026-07 | 2026-11 | 2026-10 | 2024-03 | 2020-12 | 2021-02 | 2026-02 (low) | 2008-10 |

✓ yes, ◐ partial, ✗ no, ? not confirmed. pyped, pypedigree 1.0.0; k2, kinship2 (Sinnwell, Therneau, and Schaid 2014); Pdx, Pedixplorer (Le Nézet *et al.* 2025); gg, ggpedigree (Garrison 2026); pt/QP, pedtools and QuickPed (Vigeland 2022); pjs, pedigreejs (Carver *et al.* 2018); DP, DrawPed (Schönberger, Steinhaus, and Seelow 2024); pd, ped_draw (Velinder, Lee, and Marth 2020); HF, HaploForge (Tekman *et al.* 2017); Mad, Madeline 2.0 (Trager *et al.* 2007); HP, HaploPainter (Thiele and Nürnberg 2005). Each cell was checked against the tool's own paper, documentation or source code.

### References


Bennett RL, French KS, Resta RG *et al.* Practice resource-focused revision: Standardized pedigree nomenclature update centered on sex and gender inclusivity: A practice resource of the National Society of Genetic Counselors. *Journal of Genetic Counseling* 2022;**31**(6):1238–48. https://doi.org/10.1002/jgc4.1621.

Carver T, Cunningham AP, Babb de Villiers C *et al.* pedigreejs: A web-based graphical pedigree editor. *Bioinformatics* (Oxford, England) 2018;**34**(6):1069–71. https://doi.org/10.1093/bioinformatics/btx705.

Garrison SM. ggpedigree: Visualizing pedigrees with ‘ggplot2’ and ‘plotly’. *Journal of Open Source Software* 2026;**11**(118):9434. https://doi.org/10.21105/joss.09434.

Le Nézet L, Sinnwell J, Letko A *et al.* Pedixplorer: A Bioconductor package to streamline pedigree design and visualization. *Bioinformatics* (Oxford, England) 2025;**41**(6):btaf329. https://doi.org/10.1093/bioinformatics/btaf329.

Schönberger J, Steinhaus R, Seelow D. Drawing human pedigree charts with DrawPed. *Nucleic Acids Research* 2024;**52**(W1):W61–4. https://doi.org/10.1093/nar/gkae336.

Sinnwell JP, Therneau TM, Schaid DJ. The kinship2 R package for pedigree data. *Human Heredity* 2014;**78**(2):91–3. https://doi.org/10.1159/000363105.

Tekman M, Medlar A, Mozere M *et al.* HaploForge: A comprehensive pedigree drawing and haplotype visualization web application. *Bioinformatics* (Oxford, England) 2017;**33**(24):3871–7. https://doi.org/10.1093/bioinformatics/btx510.

Thiele H, Nürnberg P. HaploPainter: A tool for drawing pedigrees with complex haplotypes. *Bioinformatics* (Oxford, England) 2005;**21**(8):1730–2. https://doi.org/10.1093/bioinformatics/bth488.

Trager EH, Khanna R, Marrs A *et al.* Madeline 2.0 PDE: A new program for local and web-based pedigree drawing. *Bioinformatics* (Oxford, England) 2007;**23**(14):1854–6. https://doi.org/10.1093/bioinformatics/btm242.

Velinder M, Lee D, Marth G. ped_draw: Pedigree drawing with ease. *BMC Bioinformatics* 2020;**21**(1):569. https://doi.org/10.1186/s12859-020-03917-4.

Vigeland MD. QuickPed: An online tool for drawing pedigrees and analysing relatedness. *BMC Bioinformatics* 2022;**23**(1):220. https://doi.org/10.1186/s12859-022-04759-y.

Weiner DJ, Wigdor EM, Ripke S *et al.* Polygenic transmission disequilibrium confirms that common and rare variation act additively to create risk for autism spectrum disorders. *Nature Genetics* 2017;**49**(7):978–85. https://doi.org/10.1038/ng.3863.
